# Detection of hypertension-range blood pressure at home using fingertip photoplethysmography from a smartphone camera: a real-world cohort study of 8,573 cuffless monitor users

**DOI:** 10.64898/2026.12.23.26371340

**Authors:** Tiago P Almeida, Fabian Jetzinger, David Perruchoud, Marat Fudim, Niklas Pilz, Josep Sola, Gregoire Wuerzner, Tomas L Bothe

**Author notes:** **Address for correspondence:** Dr Tomas L Bothe, MD, PhD, Menzies Institute for Medical Research, University of Tasmania, Level 1, Medical Science 1/17 Liverpool St, Hobart TAS 7000, Australia.

## Abstract

**Background:** Hypertension detection still relies largely on cuff measurement, which may limit opportunities for assessment. This study evaluated whether blood pressure (BP) estimates from fingertip photoplethysmographic (PPG) recordings, obtained with a smartphone camera without cuff calibration, identify hypertension-range home cuff BP during routine consumer use.

**Methods:** We analysed users of a cuffless BP monitoring system (Hilo, Aktiia SA, Switzerland) with a camera spot check (Hilo Lens, v3.3; three 30 s fingertip PPG recordings) within 10 min after three cuff-based measurements. The Hilo Lens estimate from the first recording was compared with the mean of the cuff readings. Hypertension-range BP was defined as cuff systolic/diastolic BP (SBP/DBP) ≥135/85 mmHg. Discrimination was assessed by the area under the receiver operating characteristic curve (AUROC), and sensitivity and specificity at the same cut-offs. A demographic model (age, sex, height, weight) served as comparator.

**Results:** Among 8,573 users (55.6 ± 11.0 years; 29.3% female; BMI 27.8 ± 4.9 kg/m²), 51.4% had hypertension-range reference BP. The Hilo Lens AUROC was 0.72 [95% CI 0.71, 0.73] for SBP, 0.73 [0.72, 0.74] for DBP and 0.72 [0.71, 0.73] for either, *versus* 0.63, 0.61 and 0.60 for the demographic model. For either criterion, Hilo Lens sensitivity was 68.2% [66.8, 69.6] and specificity 63.0% [61.5, 64.4].

**Conclusions:** Without a cuff or calibration, a single 30 s PPG recording with a smartphone camera discriminated hypertension-range home cuff BP moderately, and better than the demographic model. Prospective studies against standardised home or ambulatory monitoring are needed to establish its value for screening.

**Related manuscripts:** This is one of three companion manuscripts on Hilo Lens, posted simultaneously:

- The CALFREE validation study, adhering to ISO 81060-2 protocol, which validated Hilo Lens versus double auscultation;
- The COYOTE study, which compared Hilo Lens versus home blood pressure monitoring;
- The present real-world study.

## Introduction

Hypertension remains widely undetected despite effective, yet insufficiently utilised, methods of measurement. An estimated 1.4 billion adults aged 30 to 79 years had hypertension in 2024, approximately 44% of whom were unaware of their condition.^1,2^ Because hypertension is typically asymptomatic, its detection relies on blood pressure (BP) measurements performed during routine medical visits, organised screening campaigns, or opportunistic assessments, and is often not confirmed by a second visit.^3–5^ Adults with little contact with care are least likely to be aware of their hypertension,^6^ and once diagnosed, treatment and control remain incomplete, with poor adherence being a major contributor.^7^ Widening the opportunities for an initial measurement, while preserving a reliable route from an abnormal result to confirmation and treatment, is therefore a priority.

Cuff measurement remains the reference method for hypertension diagnosis and management, but its practical requirements restrict when and how assessment takes place.^8^ Accurate BP reading requires a validated device, a cuff of the correct size, suitable positioning and standardised preparation.^9,10^ Out of office confirmation by home or ambulatory BP monitoring (HBPM, ABPM) depends on access to a device and adherence to a measurement schedule over several days.^3,4,11^ Each of these requirements is a potential barrier to hypertension detection, particularly in asymptomatic individuals.

Smartphone cameras offer an additional route into BP assessment. With a fingertip placed over the camera, pulsatile changes in blood volume are recorded as a photoplethysmographic (PPG) signal. Previous work has shown that PPG waveforms carry information on BP beyond demographic predictors.^12^ In addition, a classifier running on a consumer smartwatch was able to detect signs of hypertension without cuff calibration.^13^ Therefore, a brief recording with hardware that many people already own would remove the need for a visit or a separate device before an initial assessment.

In the present study, we evaluated whether BP estimates derived from a single 30-second fingertip PPG recording using a smartphone camera, without cuff calibration, could identify elevated BP under real-world conditions. Home cuff BP measurements obtained within 10 minutes of the PPG recording served as the reference. The study was conducted in existing users of a cuffless BP monitoring system, and the performance of PPG-based models was compared with that of models based on demographic information and cuff-derived heart rate (HR).

## Methods

### Study population

This retrospective, observational cohort study analysed data generated during routine use of a commercially available wearable cuffless BP monitoring system (Hilo, Aktiia SA, Neuchâtel, Switzerland).^14–17^ All users had purchased the system voluntarily and took their measurements at home, following the product instructions (see *Data collection*), without supervision or study directed procedures.

Clinical information, including hypertension diagnosis and antihypertensive medication use, was not available. Demographic variables including age, sex, height and weight were self-reported at onboarding and treated as baseline characteristics. Data were derived from routine product use and analysed in de-identified and/or aggregated form in accordance with the device and app terms of use.

### The cuffless BP monitoring system and the spot check with mobile camera

The Hilo system consists of (1) a wrist-worn cuffless monitor (Hilo Band) that estimates BP from optical PPG signals, (2) a tubeless upper-arm oscillometric cuff (Hilo Cuff) used for periodic calibration of the wrist-worn monitor, and (3) a smartphone application (Hilo App) for data synchronisation and BP visualisation. The Hilo system has been validated according to the ANSI/AAMI/ISO 81060-2:2013 protocol, meeting the same accuracy requirements as conventional home BP monitors.^15–18^

Hilo Lens is a feature of the Hilo App, available on compatible iPhone models (Apple Inc., Cupertino, CA, USA), that allows on-demand BP spot check from fingertip PPG signals collected by the mobile camera. To perform a spot check, the user is guided by the Hilo App to place a fingertip over the rear camera, and three consecutive 30 s PPG recordings are acquired (Figure 1A). A proprietary algorithm (Hilo Lens v3.3) checks the quality of each recording, extracts features of the PPG waveform and combines them with the user’s age, sex, height and weight to estimate systolic and diastolic BP (SBP, DBP) for each valid recording. Importantly, BP estimates are generated without cuff calibration, and no cuff measurement is used as input to the algorithm. The algorithm was developed with data from users of the Hilo system, and this version was then evaluated in three complementary studies, reported as companion manuscripts: a validation against auscultation based on the ISO 81060-2 protocol (CALFREE, not published), an evaluation against cuff readings across smartphone models, cameras and skin types (COYOTE, not published), and the detection of hypertension-range BP under real-world conditions, reported here. In the present study, the BP estimate from the first 30 s recording of the spot check was used for the classification of hypertension-range BP. The mean of the estimates from all valid recordings of the same spot check (*i.e.*, corresponding to up to 90 s of signal), was examined in a secondary analysis (*Supplementary Materials*).

**Figure 1.**
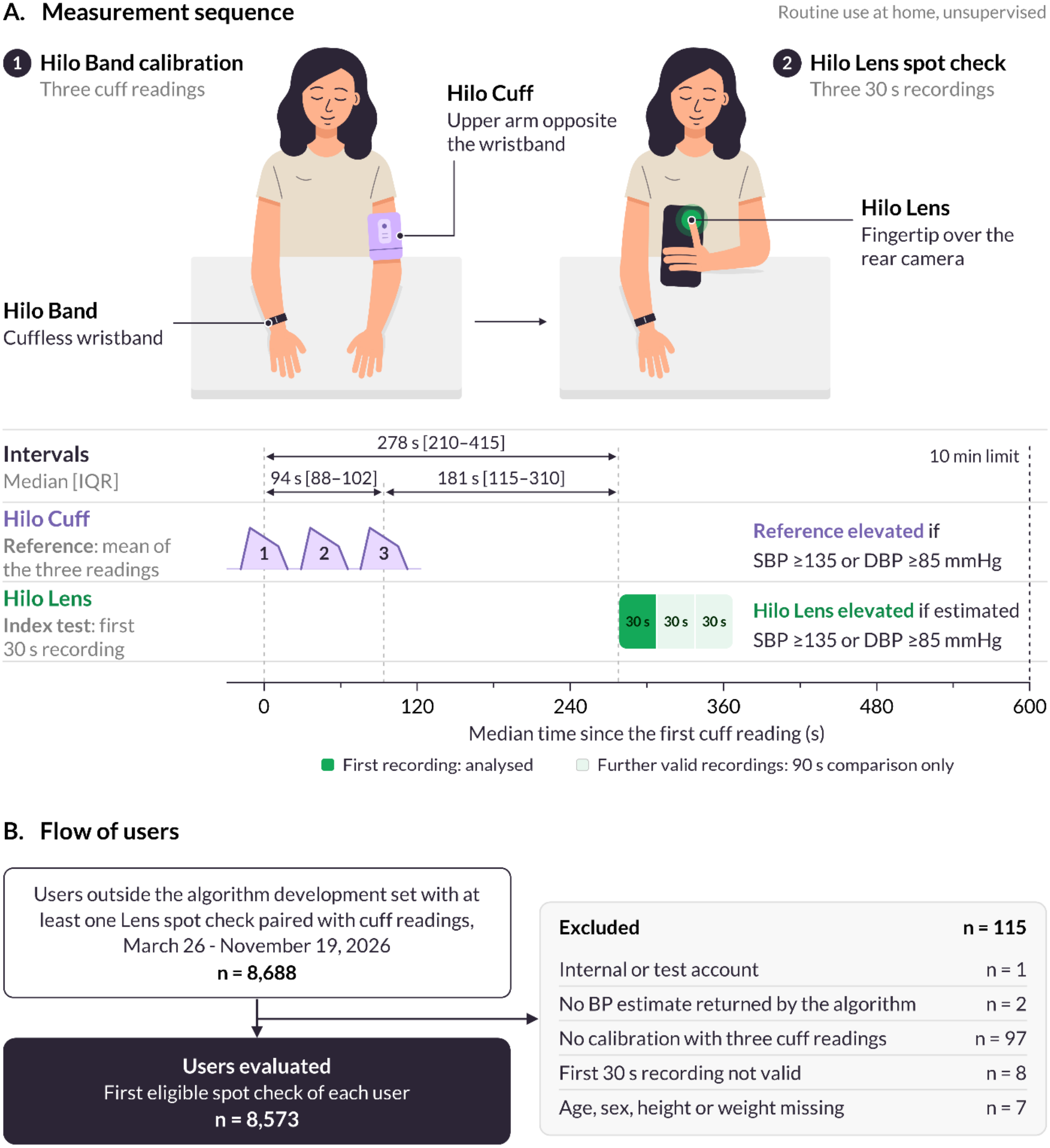
Study design. **A.** Measurement sequence. A wristband calibration with three cuff readings was followed by a Hilo Lens spot check comprising three consecutive 30 s fingertip photoplethysmographic (PPG) recordings. The blood pressure (BP) estimate from the first recording was compared with the mean of the three cuff readings; intervals are medians with interquartile range (IQR). **B.** Flow of users, with exclusions applied in the order shown.

### Data collection

Cuff-based BP measurements were performed during app-guided calibration sessions using the Hilo cuff. Users were guided by the Hilo App to rest in a seated position for at least five minutes before measurement, with their back straight, feet flat on the floor and legs uncrossed, and to position the Hilo Cuff on the bare upper arm opposite the wrist-worn monitor, with the arm supported and the cuff at heart level, remaining still and silent during three consecutive automated readings. These instructions correspond to the conditions recommended for home BP measurement with regard to rest, posture, arm position and silence.^8,9^ Automated quality control checks were applied to each reading before storage.

Hilo Lens measurements recorded between 26 March and 19 November 2026 (data cut-off) were considered. Evaluation was restricted to users whose data had not been used to develop the Hilo Lens algorithm. Users were eligible if they had at least one Hilo Lens spot check recorded within 10 min of a cuff-based calibration. Spot checks were not eligible if the algorithm returned no BP estimate, if the first 30 s recording was not valid, or if the calibration comprised fewer than three cuff readings. Users with missing age, sex, height or weight were excluded, so that Hilo Lens and all comparator models could be evaluated in the same individuals. For each remaining user, the first eligible spot check was analysed, which gave one pair of Hilo Lens and cuff measurements per user (Figure 1A).

The reference standard was the mean of the three cuff readings of the paired calibration. Three reference classifications were evaluated: hypertension-range SBP (≥135 mmHg), hypertension-range DBP (≥85 mmHg), and the combined criterion of either (SBP ≥135 mmHg or DBP ≥85 mmHg). These values are the thresholds used to define hypertension from daytime home measurements.^4,8^ The term hypertension-range BP is used throughout for a reference at or above these thresholds; because it rests on a single session, it does not denote a diagnosis of hypertension, which requires measurements repeated over several days.^8^

### Comparator models

To establish whether Hilo Lens provides information beyond readily available characteristics, four comparator models were evaluated: an age model, a cuff HR model, a demographic model (age, sex, height and weight) and a demographic model plus cuff HR. For each predictor set, separate gradient-boosted regression tree models were fitted to estimate SBP and DBP using 143,632 measurements from 31,041 users outside the evaluation cohort, following the approach used previously for wrist PPG.^12^ Hilo Lens and the four comparator models were then evaluated in the same users.

### Statistical Analysis

Discrimination of hypertension-range BP by Hilo Lens was assessed with receiver operating characteristic (ROC) curves and the area under the curve (AUROC) using Hilo Cuff BP as reference classification. For hypertension-range SBP and DBP separately, ROC curves were obtained by varying the cut-off applied to the corresponding estimate. For the combined ROC curve, the SBP and DBP thresholds were raised or lowered together by the same amount.

Sensitivity and specificity were calculated at the clinical cut-offs of 135 mmHg for SBP and/or 85 mmHg for DBP. Two further operating points were examined as context: sensitivity at a specificity of 90%, and the optimum operating point of each ROC curve (closest to its upper left corner, *Supplementary Materials*). Positive and negative predictive values were calculated from the cross-classification at the clinical cut-offs.

In sensitivity analyses, exclusion zones of ±4, ±6 and ±8 mmHg were applied around the thresholds, an approach we have used previously to account for the variability of the cuff reference.^12^ Users whose reference value fell within a zone were left out of the corresponding analysis, since a small difference in the cuff value would change their reference classification. Narrower zones of ±1 to ±5 mmHg were examined in addition (*Supplementary Materials*).

Each spot check comprises three 30 s recordings, of which only the first was used in the main analysis. To assess whether a longer acquisition improves performance, the analysis was repeated with the mean of the estimates from all valid recordings of the spot check (up to 90 s of signal). AUROC, sensitivity and specificity obtained with the two approaches were compared in the same users, and their differences are reported with 95% CI (*Supplementary Materials*).

Values are expressed as mean ± standard deviation (SD) or median (interquartile range, IQR), unless stated otherwise. Uncertainty is expressed as 95% confidence intervals (CI) obtained by bootstrap resampling of users (10,000 replicates). Comparisons between models rest on these intervals, and no hypothesis tests were performed.

## Results

### Study population

Between 26 March and 19 November 2026, 8,688 users outside the algorithm development set had at least one Hilo Lens spot check paired with cuff readings (Figure 1B, flowchart). After the exclusion of one internal or test account, two users for whom the algorithm returned no BP estimate, 97 without a calibration comprising three cuff readings, eight without a valid first 30 s recording and seven with incomplete demographic data, 8,573 users were evaluated, each contributing one pair of measurements (55.6 ± 11.0 years; 29.3% female; BMI 27.8 ± 4.9 kg/m², Table 1). Mean reference BP was 133.0 ± 14.5/82.4 ± 10.3 mmHg, close to the classification thresholds. Reference SBP was in the hypertension range in 3,601 users (42.0%) and reference DBP in 3,366 (39.3%). A total of 4,403 users (51.4%) met the combined criterion, and 2,942 (34.3%) had SBP ≥140 mmHg or DBP ≥90 mmHg.

**Table 1.** Characteristics of the evaluated users and of the paired measurements (N = 8,573).

|  | **Mean ± SD, n (%) or median [IQR]** |
|---|---|
| **Demographics** |  |
| Age, years | 55.6 ± 11.0 |
| 18-39 years | 678 (7.9) |
| 40-49 years | 1,627 (19.0) |
| 50-59 years | 3,138 (36.6) |
| 60-69 years | 2,330 (27.2) |
| ≥70 years | 800 (9.3) |
| Female sex | 2,509 (29.3) |
| Height, cm | 176.1 ± 9.4 |
| Weight, kg | 86.6 ± 18.0 |
| BMI, kg/m<sup>2</sup> | 27.8 ± 4.9 |
| <18.5 kg/m<sup>2</sup> | 51 (0.6) |
| 18.5-24.9 kg/m<sup>2</sup> | 2,383 (27.8) |
| 25.0-29.9 kg/m<sup>2</sup> | 3,882 (45.3) |
| ≥30.0 kg/m<sup>2</sup> | 2,257 (26.3) |
| **Cuff reference (mean of three readings)** |  |
| SBP, mmHg | 133.0 ± 14.5 |
| DBP, mmHg | 82.4 ± 10.3 |
| HR, bpm | 69.5 ± 11.1 |
| SD of the three SBP readings, mmHg | 2.5 ± 2.5 |
| SD of the three DBP readings, mmHg | 1.6 ± 1.4 |
| Hypertension-range SBP (≥135 mmHg) | 3,601 (42.0) |
| Hypertension-range DBP (≥85 mmHg) | 3,366 (39.3) |
| Hypertension-range SBP or DBP (combined criterion) | 4,403 (51.4) |
| SBP ≥140 mmHg or DBP ≥90 mmHg | 2,942 (34.3) |
| **Timing and acquisition** |  |
| First to last cuff reading, s | 94 [88-102] |
| Last cuff reading to Hilo Lens spot check, s, | 181 [115-310] |
| First cuff reading to Hilo Lens spot check, s | 278 [210-415] |
| Days since the first wristband calibration* | 31.4 ± 31.6 |
| Valid 30 s recordings in the spot check |  |
| Three | 7,897 (92.1) |
| Two | 501 (5.8) |
| One | 175 (2.0) |

BMI, body mass index; DBP, diastolic blood pressure; IQR, interquartile range; SBP, systolic blood pressure; SD, standard deviation. \*Available for 8,566 users.

The three cuff readings of a calibration were taken over a median of 94 s [IQR 88-102] and differed little from one another (median within-session SD 1.7 mmHg for SBP and 1.2 mmHg for DBP). The spot check followed the last cuff reading after a median of 181 s [115-310], and the first cuff reading after no more than 599 s. All three 30 s recordings were valid in 7,897 spot checks (92.1%). The analysed spot check took place a median of 30 days [9-38] after the first wristband calibration, and 18 iPhone models were represented (*Supplementary Materials*, Table S1).

### Discrimination of hypertension-range BP

Hilo Lens discriminated users with and without hypertension-range reference BP with an AUROC of 0.718 [95% CI 0.708, 0.729] for SBP, 0.731 [0.720, 0.742] for DBP and 0.718 [0.707, 0.729] for the combined criterion (Table 2; Figure 2). The corresponding values for the demographic model were 0.629 [0.617, 0.641], 0.614 [0.602, 0.627] and 0.602 [0.590, 0.613], and the intervals of the two models did not overlap for any criterion. The absolute difference in AUROC was 0.09 for SBP and 0.12 for both DBP and combined criterion. Adding cuff HR to the demographic model had little impact on discrimination (AUROC 0.603 to 0.628), and age and cuff HR alone showed little or no discrimination (AUROC 0.500 to 0.579; Table 2).

**Figure 2.**
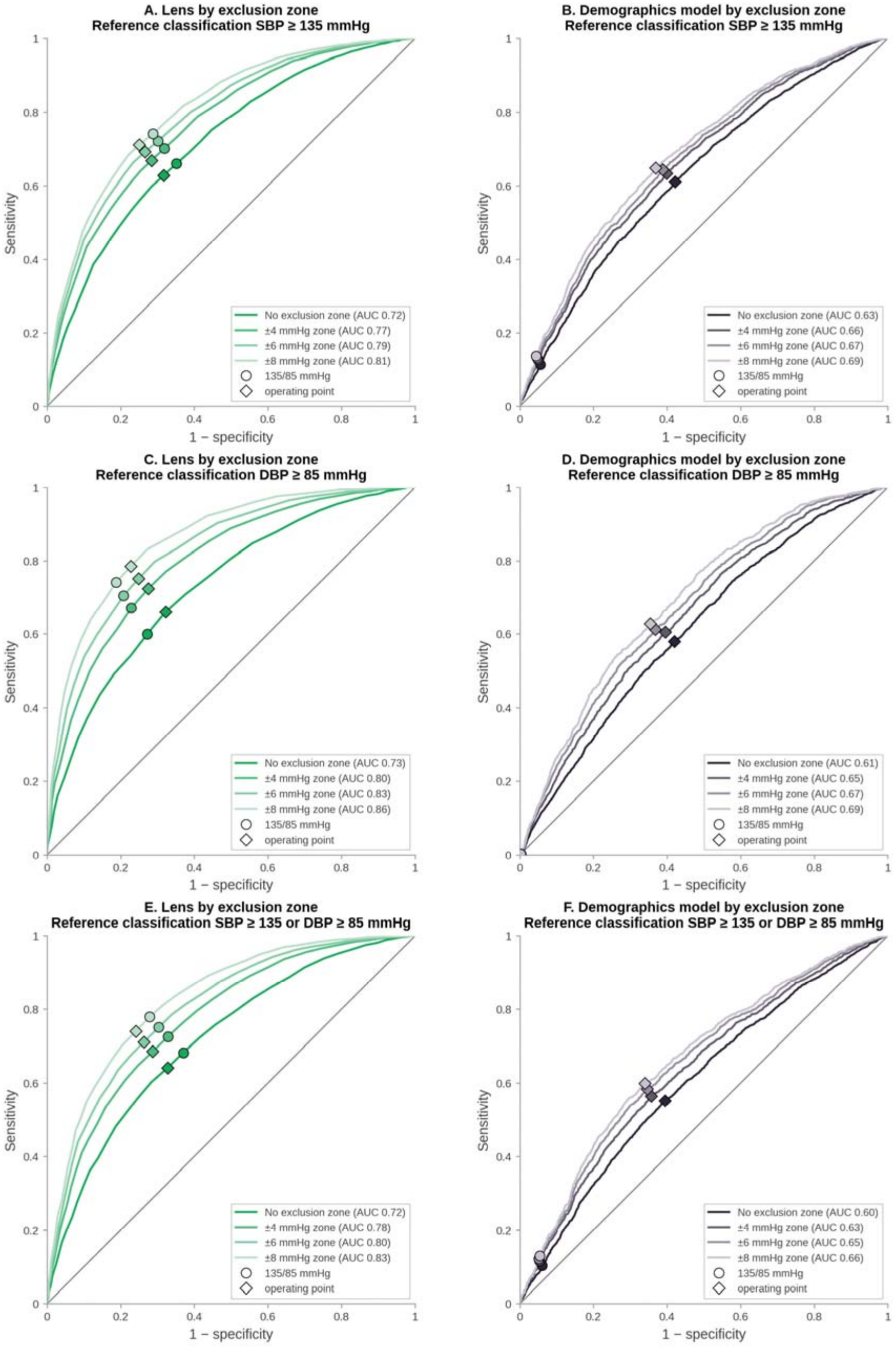
Receiver operating characteristic (ROC) curves for Hilo Lens (**A**, **C**, **E**) and the demographic model (**B**, **D**, **F**), for hypertension-range systolic blood pressure (SBP; **A**, **B**), hypertension-range diastolic blood pressure (DBP; **C**, **D**) and the combined criterion (**E**, **F**). Curves are shown without exclusion and with exclusion zones of ±4, ±6 and ±8 mmHg applied to the reference. Circles mark the clinical cut-offs (135 mmHg and 85 mmHg applied to the estimates) and diamonds mark the point of each curve closest to the upper left corner. The legends give the area under the curve (AUC) rounded to two decimals; exact values with 95% confidence intervals are given in Tables 2 and 3. The diagonal indicates no discrimination.

**Table 2.** Discrimination of hypertension-range reference blood pressure by Hilo Lens and the comparator models, and classification performance at the clinical cut-offs, without exclusion zone (N = 8,573).

| **Model** | **AUROC<br>[95% CI]** | **Sensitivity,<br>% [95% CI]** | **Specificity,<br>% [95% CI]** | **Sensitivity at<br>90% specificity, %** |
|---|---|---|---|---|
| **Hypertension-range SBP (cuff SBP ≥135 mmHg; n = 3,601)** |  |  |  |  |
| Hilo Lens | 0.718 [0.708, 0.729] | 66.0 [64.4, 67.6] | 64.8 [63.5, 66.1] | 32.3 |
| Demographic | 0.629 [0.617, 0.641] | 11.4 [10.4, 12.4] | 94.4 [93.8, 95.1] | 19.0 |
| Demographic plus cuff HR | 0.628 [0.616, 0.639] | 15.9 [14.7, 17.2] | 92.0 [91.2, 92.7] | 19.6 |
| Age | 0.503 [0.491, 0.516] | 0.0 [0.0, 0.0] | 100.0 [100.0, 100.0] | 10.3 |
| Cuff HR | 0.500 [0.488, 0.513] | 0.1 [0.0, 0.3] | 99.9 [99.8, 100.0] | 11.6 |
| **Hypertension-range DBP (cuff DBP ≥85 mmHg; n = 3,366)** |  |  |  |  |
| Hilo Lens | 0.731 [0.720, 0.742] | 60.0 [58.3, 61.6] | 72.7 [71.5, 74.0] | 35.2 |
| Demographic | 0.614 [0.602, 0.627] | 0.3 [0.1, 0.5] | 99.7 [99.5, 99.8] | 17.4 |
| Demographic plus cuff HR | 0.620 [0.608, 0.632] | 3.1 [2.5, 3.7] | 98.6 [98.3, 98.9] | 18.0 |
| Age | 0.579 [0.566, 0.591] | 0.0 [0.0, 0.0] | 100.0 [100.0, 100.0] | 12.8 |
| Cuff HR | 0.534 [0.522, 0.547] | 0.5 [0.3, 0.7] | 99.8 [99.7, 99.9] | 12.0 |
| **Combined criterion (cuff SBP ≥135 mmHg or DBP ≥85 mmHg; n = 4,403)** |  |  |  |  |
| Hilo Lens | 0.718 [0.707, 0.729] | 68.2 [66.8, 69.6] | 63.0 [61.5, 64.4] | 32.3 |
| Demographic | 0.602 [0.590, 0.613] | 10.3 [9.4, 11.2] | 93.9 [93.2, 94.6] | 16.5 |
| Demographic plus cuff HR | 0.603 [0.592, 0.615] | 15.6 [14.6, 16.7] | 90.9 [90.0, 91.7] | 17.1 |
| Age | 0.521 [0.509, 0.533] | 0.0 [0.0, 0.0] | 100.0 [100.0, 100.0] | 10.9 |
| Cuff HR | 0.502 [0.490, 0.514] | 0.4 [0.2, 0.6] | 99.8 [99.7, 100.0] | 10.9 |

Sensitivity and specificity are given with the clinical cut-offs (135 mmHg for SBP and 85 mmHg for DBP) applied to the estimates of each model; for the combined criterion, an estimate was positive when SBP ≥135 mmHg or DBP ≥85 mmHg. Confidence intervals were not calculated for sensitivity at 90% specificity. AUROC, area under the receiver operating characteristic curve; CI, confidence interval; DBP, diastolic blood pressure; SBP, systolic blood pressure. Demographic model: age, sex, height and weight.

**Table 3.** Performance of Hilo Lens and the demographic model according to the exclusion zone applied to the reference readings.

| **Exclusion zone** | **Retained, n (%)** | **Hypertension-range BP, n (%)** | **Hilo Lens AUROC [95% CI]** | **Hilo Lens sensitivity, % [95% CI]** | **Hilo Lens specificity, % [95% CI]** | **Demographic model AUROC [95% CI]** |
|---|---|---|---|---|---|---|
| **Hypertension-range SBP (cuff SBP ≥135 mmHg)** |  |  |  |  |  |  |
| None | 8,573 (100.0) | 3,601 (42.0) | 0.718 [0.708, 0.729] | 66.0 [64.4, 67.6] | 64.8 [63.5, 66.1] | 0.629 [0.617, 0.641] |
| ±4 mmHg | 6,600 (77.0) | 2,683 (40.7) | 0.767 [0.756, 0.779] | 70.1 [68.3, 71.8] | 68.2 [66.7, 69.6] | 0.659 [0.645, 0.672] |
| ±6 mmHg | 5,729 (66.8) | 2,294 (40.0) | 0.788 [0.776, 0.800] | 72.1 [70.3, 74.0] | 69.9 [68.4, 71.4] | 0.671 [0.657, 0.686] |
| ±8 mmHg | 4,866 (56.8) | 1,939 (39.8) | 0.808 [0.796, 0.820] | 74.1 [72.1, 76.0] | 71.3 [69.7, 72.9] | 0.686 [0.671, 0.701] |
| **Hypertension-range DBP (cuff DBP ≥85 mmHg)** |  |  |  |  |  |  |
| None | 8,573 (100.0) | 3,366 (39.3) | 0.731 [0.720, 0.742] | 60.0 [58.3, 61.6] | 72.7 [71.5, 74.0] | 0.614 [0.602, 0.627] |
| ±4 mmHg | 5,990 (69.9) | 2,154 (36.0) | 0.799 [0.787, 0.810] | 67.1 [65.2, 69.1] | 77.1 [75.8, 78.5] | 0.651 [0.637, 0.665] |
| ±6 mmHg | 4,820 (56.2) | 1,681 (34.9) | 0.830 [0.818, 0.842] | 70.5 [68.3, 72.7] | 79.2 [77.8, 80.6] | 0.674 [0.659, 0.690] |
| ±8 mmHg | 3,805 (44.4) | 1,274 (33.5) | 0.861 [0.849, 0.873] | 74.1 [71.7, 76.5] | 81.3 [79.7, 82.8] | 0.694 [0.677, 0.711] |
| **Combined criterion (cuff SBP ≥135 mmHg or DBP ≥85 mmHg)** |  |  |  |  |  |  |
| None | 8,573 (100.0) | 4,403 (51.4) | 0.718 [0.707, 0.729] | 68.2 [66.8, 69.6] | 63.0 [61.5, 64.4] | 0.602 [0.590, 0.613] |
| ±4 mmHg | 6,140 (71.6) | 3,214 (52.3) | 0.775 [0.764, 0.787] | 72.6 [71.1, 74.1] | 67.2 [65.4, 68.8] | 0.632 [0.619, 0.646] |
| ±6 mmHg | 5,006 (58.4) | 2,668 (53.3) | 0.803 [0.791, 0.814] | 75.1 [73.4, 76.7] | 69.7 [67.8, 71.5] | 0.651 [0.636, 0.666] |
| ±8 mmHg | 4,065 (47.4) | 2,205 (54.2) | 0.830 [0.818, 0.843] | 77.9 [76.2, 79.6] | 72.2 [70.1, 74.2] | 0.664 [0.648, 0.681] |

Percentages of users retained refer to the 8,573 evaluated users; percentages with hypertension-range blood pressure (BP) refer to the users retained. Sensitivity and specificity are given at the clinical cut-offs (135 mmHg and 85 mmHg applied to the Hilo Lens estimates). AUROC, area under the receiver operating characteristic curve; CI, confidence interval; DBP, diastolic BP; SBP, systolic BP.

### Classification at the clinical cut-offs

With the clinical cut-offs applied to the Hilo Lens estimates, sensitivity and specificity for the combined criterion were 68.2% [95% CI 66.8, 69.6] and 63.0% [61.5, 64.4] (Table 2). Of the 4,403 users with hypertension-range reference BP, 3,004 (68%) were correctly classified as positive by Hilo Lens and 1,399 (32%) were missed. Of the 4,170 users without hypertension-range reference BP, 2,627 (63%) were correctly classified as negative by Hilo Lens and 1,543 (37%) were falsely classified as positive. For the combined criterion, the positive and negative predictive values were 66.1% and 65.3%, respectively. For hypertension-range SBP, sensitivity was 66.0% [64.4, 67.6] and specificity 64.8% [63.5, 66.1]. For hypertension-range DBP, they were 60.0% [58.3, 61.6] and 72.7% [71.5, 74.0].

The comparator models seldom returned estimates above the clinical cut-offs, as expected for models whose estimates vary little around the cohort mean. Their sensitivity at these cut-offs was accordingly low (0 to 15.9%) and their specificity high (90.9 to 100%), so that a comparison with Hilo Lens at this operating point is uninformative (*Supplementary Materials*, Table S2).

At a common specificity of 90%, the sensitivity of Hilo Lens for the combined criterion was 32.3%, compared with 16.5% for the demographic model and 10.9% for age alone or cuff HR alone, where a model without discrimination would reach 10%. At the optimum operating point of each ROC, Hilo Lens reached a sensitivity of 64.1% [59.8, 69.0] and a specificity of 67.3% [62.5, 72.3] for the combined criterion, against 55.2% [53.4, 60.9] and 60.6% [54.8, 62.6] for the demographic model (*Supplementary Materials*, Table S2).

### Exclusion of reference readings near the thresholds

Excluding users whose reference readings lay close to the thresholds removed between 23.0% and 55.6% of the cohort, when moving from ±4 to ±8 mmHg exclusion zone (Table 3). The AUROC of Hilo Lens rose steadily with the width of the zone: for the combined criterion, from 0.718 without exclusion to 0.775 [95% CI 0.764, 0.787], 0.803 [0.791, 0.814] and 0.830 [0.818, 0.843] with zones of ±4, ±6 and ±8 mmHg, respectively. The same pattern was seen for SBP (0.767, 0.788 and 0.808) and for DBP (0.799, 0.830 and 0.861) classifications. With the ±8 mmHg zone, sensitivity and specificity for the combined criterion at the clinical cut-offs were 77.9% [76.2, 79.6] and 72.2% [70.1, 74.2]. Narrower zones produced a gradual increase (*Supplementary Materials*, Figure S1).

The demographic model did not keep pace (Table 3; Figure 2). For the combined criterion, its AUROC rose from 0.602 without exclusion to 0.664 [95% CI 0.648, 0.681] with the ±8 mmHg zone, a modest gain of 0.06, about half of the 0.11 gained by Hilo Lens. For this criterion, each widening of the zone moved the confidence interval of Hilo Lens clear of the previous one, whereas the intervals of the demographic model overlapped from the ±4 mmHg zone onwards. The difference between the two models thus widened from 0.12 to 0.17, and even with the ±8 mmHg zone the demographic model remained below the AUROC of Hilo Lens without any exclusion (0.718 [0.707, 0.729]). For SBP and DBP, the difference likewise widened (from 0.09 to 0.12 and from 0.12 to 0.17, respectively), and the demographic model again remained below Hilo Lens without exclusion.

### First 30 s recording compared with the full spot check

Replacing the estimate from the first 30 s recording by the mean of all valid recordings of the spot check had little effect on classification performance. With the first recording alone, the AUROC was lower by 0.004 for SBP [95% CI of the difference -0.007, -0.002] and by 0.005 for DBP [-0.008, -0.002]. For the combined criterion, the differences in sensitivity (-0.1 percentage points [-0.8, 0.6]) and specificity (-0.2 percentage points [-1.0, 0.6]) were compatible with no change (*Supplementary Materials*, Table S3 and Figure S2).

## Discussion

To our knowledge, this is the first large-scale real-world demonstration that a smartphone camera can detect hypertension-range BP at home, from a single 30 s fingertip PPG recording and without a cuff. In 8,573 users of a consumer cuffless BP monitoring system, BP estimates from 30 s recordings discriminated users with and without a home cuff reading in the hypertension range with an AUROC of 0.72, a sensitivity of 68.2% and a specificity of 63.0% at the clinical cut-offs. Discrimination was similar for SBP and DBP, clearly exceeded that of models based on demographics and cuff HR (AUROC 0.60 to 0.63), and held in users whose data had played no part in the development of the algorithm. The recordings were made under real-world conditions, with no cuff, no calibration, no supervision and no dedicated hardware: users made them themselves, at home, on 18 smartphone models, in 30 s. Informative optical signals can therefore be collected well beyond the laboratory, which opens the way to the evaluation of screening wherever a compatible smartphone is available.

### Beyond heart rate and demographics

A recurrent concern about cuffless methods is that their apparent performance may reflect characteristics such as age, sex and body size more than the measured signal.^19,20^ The present results answer that concern directly, and extend the answer to HR, the other quantity that a pulse recording readily provides. HR alone was at or near chance (AUROC 0.50 to 0.53): The performance of Hilo Lens therefore cannot be explained by HR alone. Age alone did little better (0.50 to 0.58), and the demographic model stopped at an AUROC of 0.60 to 0.63, with or without HR, well below the 0.72 to 0.73 of Hilo Lens. The contrast sharpened when reference values close to the thresholds were excluded: for the combined criterion, the AUROC of Hilo Lens climbed to 0.83, with no overlap between the confidence intervals of successive zones, whereas the demographic model gained about half as much and, even with about half of the cohort excluded, did not reach the level at which Hilo Lens started. In other words, neither HR nor demographic characteristics can account for the performance of Hilo Lens. These results show that the optical signal carries BP information that is not present in these characteristics, in line with our recent findings on wrist PPG.^12^

### Clinical implications for hypertension screening

Hypertension detection relies on a first BP measurement that many individuals do not actively seek, because the disease is predominantly asymptomatic. An estimated 600 million adults are unaware of their hypertension,^1,2^ and for them the first obstacle is that first measurement. A 30 s recording with a smartphone camera that many people already own removes the need for a visit or a dedicated device: a first measurement becomes available on demand, wherever the person is. Consistent with this view, the 2026 guidelines of the International Society of Hypertension (ISH) recognise that novel tools implemented in smartwatches may be useful for hypertension screening in apparently healthy individuals, provided that the diagnosis is confirmed with conventional cuff measurements.^21^ A smartphone approach would serve the same purpose: an additional route into assessment for people who are not otherwise measured, in which a positive result prompts confirmation by HBPM or ABPM.^11,22^

Accepted methods of BP assessment agree only partially with one another, which leads to inconsistent classification and adds to the wider challenge of population screening. Against ABPM, initial office screening had a pooled sensitivity of 54% and a specificity of 90%,^3^ and HBPM a sensitivity of 82% to 90% and a specificity of 53% to 84%.^22,23^ Against a home cuff reading taken within 10 min, and at the clinical cut-offs, Hilo Lens did not identify 32% of users with a reading in the hypertension range and flagged 37% of those without one. In a screening pathway, the first error means false reassurance and the second an unnecessary confirmatory measurement. Therefore, more than a perfect first test, screening needs one that people will take, followed by reliable confirmation. Even with imperfect sensitivity, an easier first measurement could have value at the population level if it brings enough previously unscreened people into effective assessment.

### Cuffless screening in the context of other technologies

Two smartwatch classifiers that require no cuff calibration have recently been evaluated for the detection of hypertension. The first, developed by Google, reached a sensitivity of 65.8% at a specificity of 90.0% against 24 h ABPM, from about one week of passive wear at an average of 14.7 hours a day.^13^ The second, the Hypertension Notification Feature of the Apple Watch, analyses 30 days of passive data and reached a sensitivity of 41.2% at a specificity of 92.3% against a 30 day home BP average of at least 130/80 mmHg, rising to 53.7% for an average of at least 135/85 mmHg.^24^ Hilo Lens works on a different timescale: where these classifiers accumulate a week to a month of passive data from a wearable, it returns an estimate on demand, from 30 s with a smartphone. With that single recording, it reached a sensitivity of 68.2% with a specificity of 63.0% at the clinical cut-offs, its prespecified operating point, and a sensitivity of 32.3% when specificity was set to 90%. These operating points reflect different uses: a passive notification sent to every wearer calls for few false alerts, whereas a spot check started by the user and followed by a cuff measurement can accept more false alerts in exchange for fewer missed cases.

Smartphone cameras have been used for BP assessment in two other ways. With cuff calibration, fingertip PPG (OptiBP) has met the requirements of the AAMI/ESH/ISO universal standard in supervised studies,^25^ but the need for a cuff before use removes much of the advantage for screening. Without calibration, a facial video application (Lifelight) had a sensitivity of 70.1% and a specificity of 71.7% against auscultation in a laboratory study of 85 participants,^26^ but a sensitivity of 4% to 10% in a field evaluation in adults with darker skin tones in Nigeria,^27^ and a fingertip PPG model identified 25 of 45 undiagnosed participants with BP of at least 140/90 mmHg at a specificity of 89.1% in a recent preprint.^28^ None of these results can be compared directly with the present findings: they come from prospective studies with a reference measured under protocol, such as 24 h ABPM, a 30 day home average or auscultation, whereas we evaluated a calibration-free method in 8,573 users under real-world conditions, without supervision and against a single home cuff session. Under supervised conditions, with auscultation as the reference, the same version of the Hilo Lens algorithm reached an AUROC of 0.85 for BP of at least 140/90 mmHg in 85 adults, with a sensitivity of 61.7% and a specificity of 91.2% (not published), against an AUROC of 0.72 in the present study. However, differences in study populations, reference methods and BP thresholds preclude direct comparison. For Hilo Lens as for Lifelight, performance was thus lower in the field than under supervision, which shows why evaluation under real-world conditions is needed. Part of this difference is likely to come from the reference itself, since even two validated oscillometric devices differed markedly in a simulated home setting.^29^ Extending a spot check from 30 s to 90 s brought almost no gain here, whereas discrimination in the Google study improved with the amount of data,^13^ which points to repeated recordings on different occasions as a potential next step.

### Limitations and future directions

Several limitations must be considered for the interpretation of these findings. First, the reference was a single session of three home cuff readings and not sustained hypertension defined by standardised HBPM or ABPM. BP measurements were performed under real-world conditions, with no control of the measurement environment. BP may have changed in the minutes between the cuff readings and the optical recording. The higher AUROCs after exclusion of reference values near the thresholds show better separation in the retained subsets, as expected where the random error of the cuff reference can itself change the classification. However, these exclusions also remove up to half of the cohort, including people whose BP lies close to clinically relevant thresholds, and the analysis without exclusions therefore remains the principal result.

Second, the cohort was selected. Users had purchased a BP monitoring system, owned a compatible iPhone and chose to perform a spot check. Half had a reference reading in the hypertension range, 71% were men and 73% were aged 50 years or older, and their hypertension and treatment status were unknown. Performance in people who are unaware of their BP, who are the target of screening, may differ, as may that of the demographic comparators.

Finally, an AUROC describes how well individuals are ranked. Numerical accuracy and performance according to skin type and smartphone model were not assessed here and are reported in the companion studies. The ability to follow changes within an individual, diagnostic yield, effects on participation in screening, cost effectiveness and clinical outcomes remain to be established. The failure of an earlier smartphone BP application shows why convenience must be accompanied by an evaluation specific to each device.^30^ Future studies should include people without a previous diagnosis of hypertension or current antihypertensive treatment, use an independent diagnostic reference such as standardised HBPM or ABPM, and report the full acquisition and referral pathway.

## Conclusion

In this large real-world cohort of 8,573 users of a cuffless BP monitoring system, BP estimates from a single 30 s fingertip PPG recording with a smartphone camera, obtained without cuff calibration, showed moderate discrimination of hypertension-range home cuff BP (AUROC 0.72), with a sensitivity of 68.2% and a specificity of 63.0% at the clinical cut-offs, and better discrimination than models based on demographics and HR. Used at the population level, such an easily accessible screening tool might benefit public health, provided that it leads to additional completed assessments and confirmed diagnoses, with an acceptable burden of missed cases and unnecessary referrals. Prospective validation against standardised home or ambulatory monitoring in people not yet diagnosed, and evaluation of the subsequent care pathway, are the next steps.

## Data Availability

All data produced in the present study are available upon reasonable request to the authors.

## Acknowledgements

The authors wish to express their gratitude to Fariba Tohidinezhad for her valuable comments.

## Disclosure of Interest

TPA, FJ, DP, JS and TLB are employees of Aktiia SA. GW is a clinical advisor of Aktiia SA. The remaining authors declare no competing interests.

## Data Availability Statement

The datasets presented in this article are not readily available, but the data that support the findings of this study can be made available by Aktiia SA. However, restrictions apply to the availability of these data, which were used under license for the current study, and so are not publicly available. Therefore, availability of such data may be limited, and any access, if permissible, is subject not only to a justifiable request to be approved by Aktiia, but also to specific terms and conditions to be agreed. Requests to access the datasets should be directed to.

## Funding Statement

Aktiia SA (Neuchâtel, Switzerland), the manufacturer of Hilo Lens, funded the data analysis and the preparation of the manuscript, and designed and conducted the study. No dedicated funding was provided for data collection, which originated from users’ routine use of the Hilo App. No external funding was received.

## Ethical Approval Statement

By using the commercially approved Hilo by Aktiia device, users are made aware and have consented to the further use of their data, in anonymised form, for studies led by Aktiia. For clarity purposes, those studies do not request any additional participation or action from users other than the standard use of the device, nor are they aimed for profiling purposes or any other kind of test or evaluation on humans. As such and according to the local legislation and institutional requirements, a general consent is sufficient and without the need for an ethical committee’s approval.

## Pre-registered Clinical Trial Number

Not applicable.

## Supplementary Materials

*Detection of hypertension-range blood pressure at home using fingertip photoplethysmography from a smartphone camera: a real-world cohort study of 8,573 cuffless monitor users*

**Supplementary Table S1.**
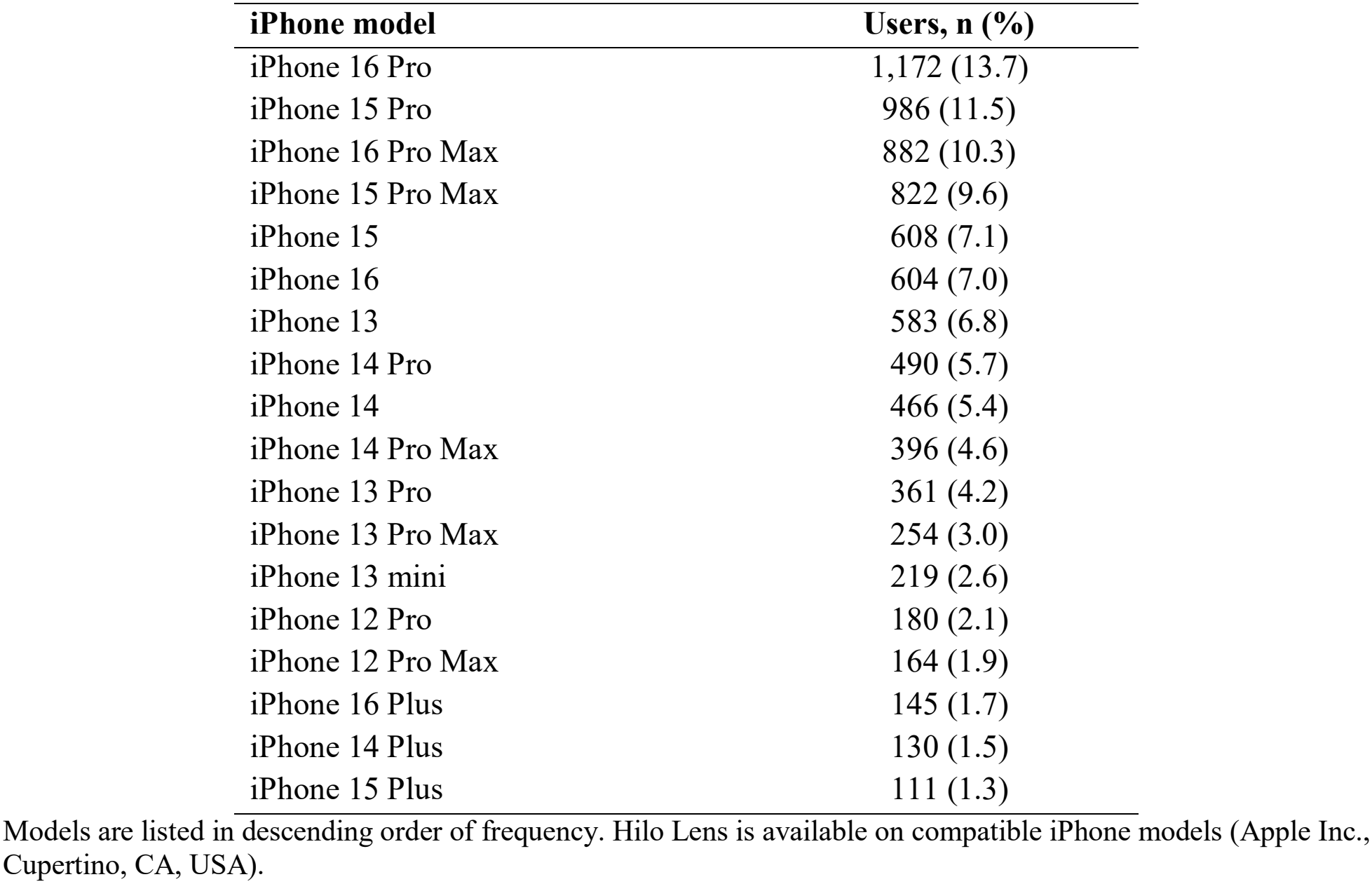
Smartphone models used for the analysed Hilo Lens spot checks (N = 8,573).

**Supplementary Table S2.** Sensitivity and specificity of Hilo Lens and the comparator models at the point of each receiver operating characteristic curve closest to its upper left corner, without exclusion zone (N = 8,573).

| **Model** | **Sensitivity, % [95% CI]** | **Specificity, % [95% CI]** |
|---|---|---|
| **Hypertension-range SBP (cuff SBP ≥135 mmHg; n = 3,601)** |  |  |
| Hilo Lens | 62.8 [60.0, 67.3] | 68.3 [63.9, 71.8] |
| Demographic model | 61.1 [56.2, 63.6] | 57.8 [55.6, 62.9] |
| Demographic model plus cuff HR | 61.4 [54.3, 64.3] | 57.0 [54.5, 64.5] |
| Age | 50.2 [46.6, 51.7] | 51.9 [50.7, 55.6] |
| Cuff HR | 49.8 [43.3, 53.4] | 49.2 [45.8, 56.3] |
| **Hypertension-range DBP (cuff DBP ≥85 mmHg; n = 3,366)** |  |  |
| Hilo Lens | 66.1 [64.5, 68.4] | 67.8 [66.0, 69.0] |
| Demographic model | 58.0 [52.6, 64.0] | 58.0 [52.5, 64.0] |
| Demographic model plus cuff HR | 58.0 [54.5, 63.6] | 58.8 [53.7, 62.7] |
| Age | 61.4 [52.7, 63.3] | 50.1 [48.7, 58.3] |
| Cuff HR | 51.5 [49.7, 57.5] | 53.6 [48.0, 55.5] |
| **Combined criterion (cuff SBP ≥135 mmHg or DBP ≥85 mmHg; n = 4,403)** |  |  |
| Hilo Lens | 64.1 [59.8, 69.0] | 67.3 [62.5, 72.3] |
| Demographic model | 55.2 [53.4, 60.9] | 60.6 [54.8, 62.6] |
| Demographic model plus cuff HR | 55.0 [52.2, 60.1] | 60.9 [55.7, 64.2] |
| Age | 48.5 [45.1, 57.5] | 55.6 [47.0, 59.8] |
| Cuff HR | 47.7 [44.0, 55.3] | 52.5 [45.3, 57.0] |

The operating point was selected in the evaluation data, so these estimates are optimistic; the corresponding thresholds are not reported. CI, confidence interval; DBP, diastolic blood pressure; SBP, systolic blood pressure.

**Supplementary Table S3.**
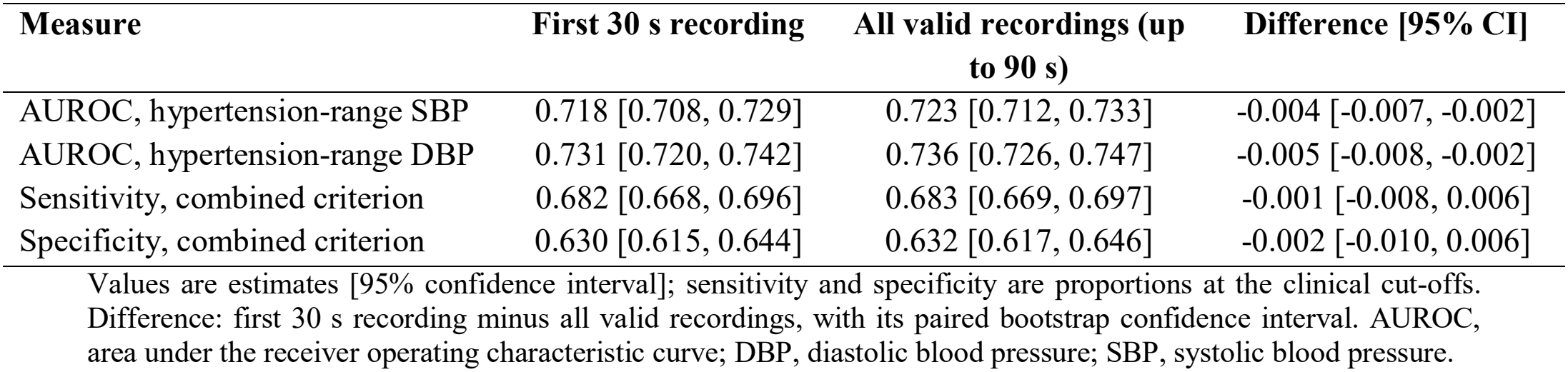
Performance of the estimate from the first 30 s recording compared with the mean of all valid recordings of the spot check, in the same 8,573 users.

| **Measure** | **First 30 s recording** | **All valid recordings (up to 90 s)** | **Difference [95% CI]** |
|---|---|---|---|
| AUROC, hypertension-range SBP | 0.718 [0.708, 0.729] | 0.723 [0.712, 0.733] | -0.004 [-0.007, -0.002] |
| AUROC, hypertension-range DBP | 0.731 [0.720, 0.742] | 0.736 [0.726, 0.747] | -0.005 [-0.008, -0.002] |
| Sensitivity, combined criterion | 0.682 [0.668, 0.696] | 0.683 [0.669, 0.697] | -0.001 [-0.008, 0.006] |
| Specificity, combined criterion | 0.630 [0.615, 0.644] | 0.632 [0.617, 0.646] | -0.002 [-0.010, 0.006] |

Values are estimates [95% confidence interval]; sensitivity and specificity are proportions at the clinical cut-offs. Difference: first 30 s recording minus all valid recordings, with its paired bootstrap confidence interval. AUROC, area under the receiver operating characteristic curve; DBP, diastolic blood pressure; SBP, systolic blood pressure.

## Supplementary Figures

**Supplementary Figure S1.**
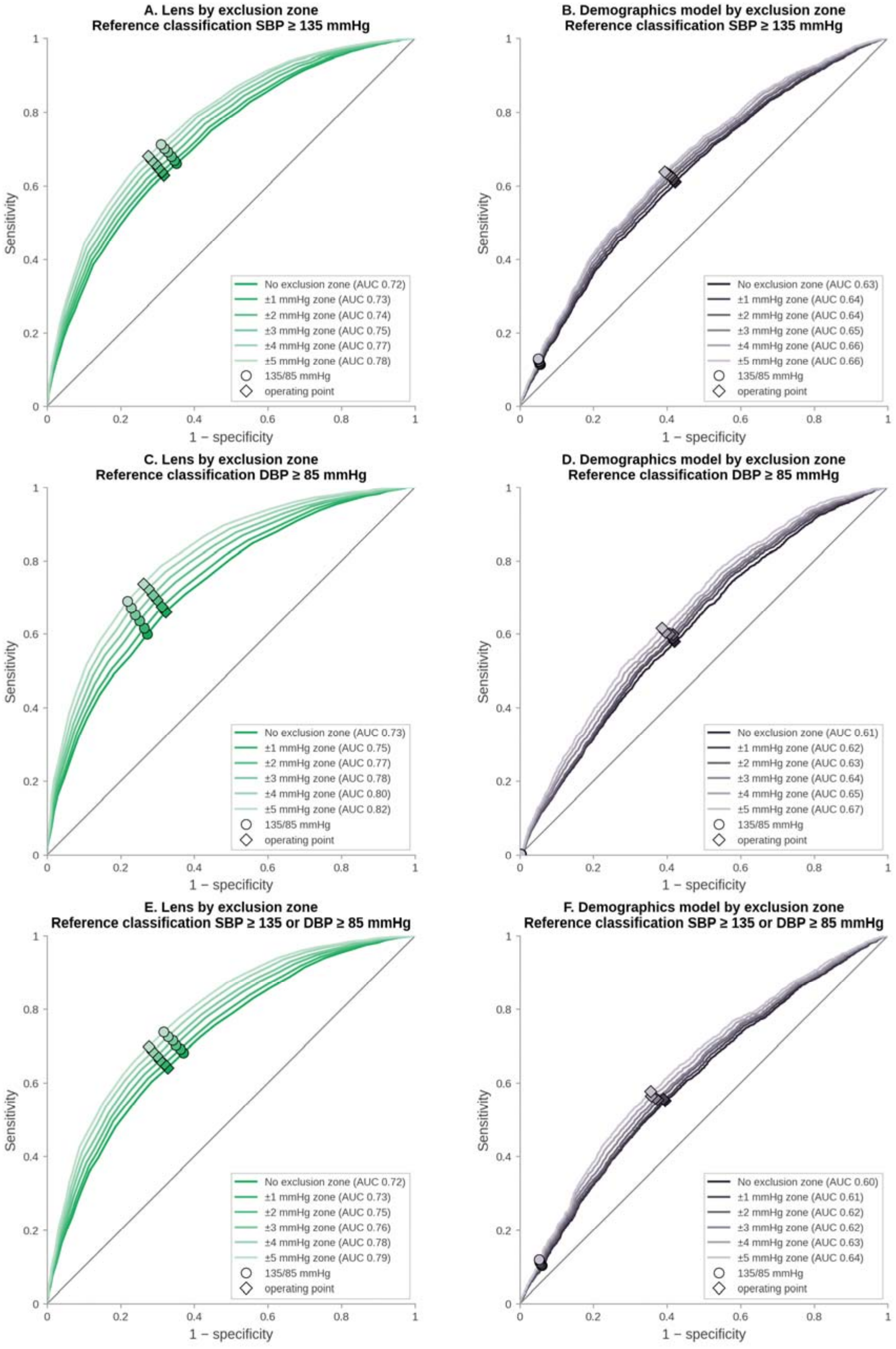
Receiver operating characteristic curves for Hilo Lens (**A**, **C**, **E**) and the demographic model (**B**, **D**, **F**) with exclusion zones of ±1 to ±5 mmHg applied to the reference, for hypertension-range systolic blood pressure (**A**, **B**), hypertension-range diastolic blood pressure (**C**, **D**) and the combined criterion (**E**, **F**). Symbols as in Figure 2.

**Supplementary Figure S2.**
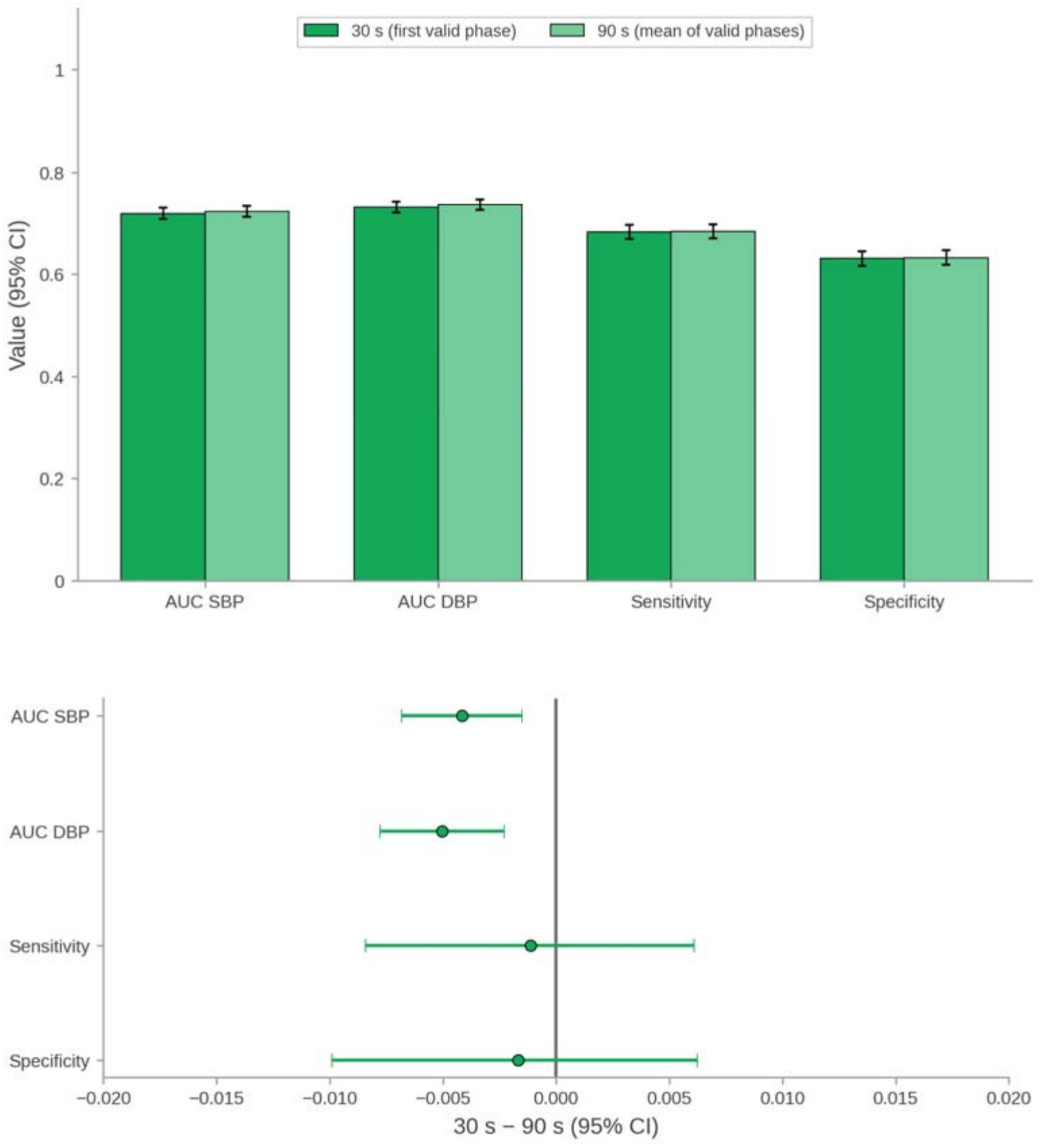
Performance with the first 30 s recording and with the mean of all valid recordings of the spot check (labelled 90 s). Upper panel: area under the receiver operating characteristic curve (AUC) for hypertension-range systolic (SBP) and diastolic (DBP) blood pressure, and sensitivity and specificity for the combined criterion at the clinical cut-offs, with 95% confidence intervals. Lower panel: paired differences (30 s minus 90 s) with 95% confidence intervals.

